# Influencing Factors, Predictability, Prevention, and Treatment of Depressive Symptoms (DEPRESS): Study Protocol

**DOI:** 10.64898/2026.12.15.26370141

**Authors:** Magdalena Saeckler, Amelie Voelkel, Katharina Koerber, Alexander Lassner, Christine Scheidler, Emanuel Wiese, Miriam Schaub, Anna Muzalyova, Ludwig Christian Hinske, Simone Fischer, Lino Braadt, Michael Ertl, Christine Meisinger, Alkomiet Hasan, Astrid Roeh, Wolfgang Strube

**Affiliations:** Department of Psychiatry and Psychotherapy, Faculty of Medicine, University of Augsburg, Bezirkskrankenhaus, Augsburg, Germany; Institute for Digital Medicine, University Hospital Augsburg, Augsburg, Germany; DZPG (German Center for Mental Health), Partner Site München/Augsburg; Epidemiology, Medical Faculty, University of Augsburg, Augsburg, Germany; Department of Neurology and Clinical Neurophysiology, University Hospital Augsburg, Augsburg, Germany; Department for Anesthesiology, LMU University Hospital Munich, Munich, Germany

**Author notes:** shared last authorship (Astrid Roeh, Wolfgang Strube). **Corresponding author:** Magdalena Säckler Bezirkskrankenhaus Augsburg Geschwister-Schoenert Str. 1, D-86156 Augsburg, Germany, Mail.

**Keywords:** Depressive symptoms, Predictive and protective factors, Prevention and treatment, Online cohort study, Longitudinal design, Somatic comorbidity

## Abstract

**Background:** The DEPRESS (Depression – Education, Prevention and Recovery Support) cohort study is a study investigating influencing factors, predictors, preventive factors and therapy of depressive symptoms across the spectrum of treatment diagnoses.

**Methods:** The DEPRESS study is a monocentric cohort study. Participants are recruited while receiving in- or outpatient treatment at the Department of Psychiatry, Psychotherapy, and Psychosomatics at the University of Augsburg (BKH Augsburg). The primary objective is to identify patients at different stages of depressive symptom development and to track the progression of depressive symptoms over a period of 12 months. By means of repeated assessments of personal, clinical, lifestyle-related and environmental factors, it aims to identify predictive factors for depressive symptom trajectories, with particular attention to the impact of somatic comorbidities.

**Discussion:** The strengths of the study lie in its prospective design and comprehensive real-world dataset, which together enable a nuanced analysis of relevant risk and protective factors for the development and persistence of depressive symptoms.

Trial registration The study was prospectively registered in the German Clinical Trials Registry (DRKS; registration number: DRKS00033823, date of registration: 06.03.2024).

## Introduction

When discussing depression and depressive symptoms, major depressive disorder (MDD) is often the primary focus. However, depressive symptoms can manifest in various forms and constellations and are considered to not only affect mental well-being, but also having a profound impact on physical condition and quality of life (1). The connection between depressive symptoms and somatic illnesses is particularly challenging and in case of somatic disorders (e.g. coronary heart disease, stroke, cancer and many others) the point prevalence of experiencing depressive symptoms has been reported to increase up to 41% (2,3). Hence, in addition to the clinical picture of unipolar depression, comorbid depression in conjunction with somatic illnesses poses another and highly prevalent clinical presentation of depressive symptoms. (4,5)

There are various reasons for the interaction between somatic illnesses and depressive symptoms, both in one direction and the other, including major depression (5,6). Biologically, many chronic physical conditions – such as diabetes or cardiovascular diseases, are associated with low-grade inflammation, which can increase the risk of developing depression (7). In addition, somatic diseases can disrupt the regulation of neurotransmitters (e.g. serotonin, noradrenaline) or hormones (e.g. cortisol, dopamine), thereby increasing vulnerability to depressive symptoms (8). Moreover, specific medications used to treat somatic diseases, such as corticosteroids, beta blockers or certain chemotherapies, may induce or worsen depressive symptoms by affecting mood regulation or by altering brain neurochemistry. (9–11). Taken together, the occurrence of depressive symptoms is a serious public health concern, given their high prevalence (12) and in particular in case of an underlying or comorbid interaction between somatic illnesses and depression. On the one hand, depressive symptoms can worsen the course of somatic illnesses by reducing overall quality of life (13,14). On the other hand, somatic illnesses (e.g. coronary heart disease) can act as stress factors that trigger or intensify depressive symptoms (15).

Although many influencing factors are known to contribute to the development of depressive symptoms, it is unclear to what extent these factors are relevant at the onset of the symptom burden. In general, the bidirectional relationship between mental and somatic illnesses is complex despite extensive research, not yet fully understood (16). Due to their complexity, these comorbid conditions require an interdisciplinary approach that includes both psychotherapeutic and pharmacological strategies to improve patients’ mental and physical health (17). Building on these insights, it is crucial to explore whether specific characteristics or markers can help predict depressive symptoms and their progression, while also generating insights into potential future treatment strategies adapted towards the individual needs of patients affected with depressive symptoms and somatic disorders (18). This is precisely the focus of our DEPRESS cohort study, the study protocol for which we present in this article. In this longitudinal study, the patients’ primary treatment diagnoses are, while considered, not the main focus. Rather, the study aims at taking a transdiagnostic look both at depressive symptoms, other psychiatric symptoms, and their interplay with somatic symptoms, diagnoses, and respective potential influencing factors in the form of biomarkers, including blood samples.

## Objectives of DEPRESS

As a primary confirmatory hypothesis, DEPRESS seeks to examine whether depressive symptom severity at baseline and follow-up (PHQ-9), together with additional clinical and lifestyle predictors, significantly predicts health-related quality of life at 12 months. All additional analyses, such as trajectory modeling of depressive symptoms and comparisons with parallel cohorts, are classified as secondary and exploratory objectives.

As secondary endpoints, DEPRESS aims to explore how depressive symptoms (with and without comorbid somatic diseases) develop over a maximum period of 12 months in in- and outpatients in an acute psychiatric setting. Personal characteristics, lifestyle factors, and clinical information are collected with the aim of relating to the development and course of depressive symptoms, thereby providing a foundation for the future development of targeted, personalized therapeutic approaches. An additional objective is to enable comparisons with parallel ongoing cohorts to enhance the generalizability and contextual understanding of the findings.

## DEPRESS study design and methods

The present study is part of the digiBRAVE project (digital Bavarian early diagnosis, prevention, and treatment program for depression), conducted at the University Hospital of Augsburg and the District Hospital of Augsburg. The project aims to promote health and reduce the burden of disease through targeted digital prevention, diagnosis, and treatment of comorbid depression in somatic disorders. It is based on interdisciplinary collaboration among the fields of digital medicine, psychiatry and psychotherapy, neurology, ethics, general medicine, and epidemiology. The project is funded by the Bavarian State Ministry of Health and Care. Within this framework, a link to the DESIE cohort (Depression in Somatic Illness Evaluation) is established. The DESIE study comprises patients who are hospitalized or treated in the outpatient departments of the University Hospital Augsburg due to severe somatic diseases, with a particular focus on individuals with stroke, myocardial infarction, peripheral artery disease, and systemic inflammatory conditions such as chronic inflammatory bowel disease and rheumatoid arthritis (19).

### Recruitment sources for DEPRESS

The participants of the study are recruited while undergoing in- or outpatient treatment at the Department of Psychiatry, Psychotherapy, and Psychosomatics at the University of Augsburg (BKH Augsburg). The hospital is the largest psychiatric facility in Bavarian Swabia, with 326 inpatient beds, 32 day-patient beds, and a large outpatient department. Each year, over 3.000 individuals diagnosed with ICD-10 diagnoses of depression (F32.1-3 and F33.1-3) are treated as inpatients, or day patients, or outpatients.

### DEPRESS study population

All individuals (≥ 18 -99 years old) receiving inpatient, day-care, or outpatient treatment at BKH Augsburg are in principle eligible to participate in the DEPRESS study. All eligibility and exclusion criteria are shown in Table 1 [Table 1 after this paragraph]. Furthermore, participants must have an active email address to receive invitations to the online questionnaires, which are standardized and sent via the platform REDCap (hosted at UK Augsburg). REDCap (Research Electronic Data Capture) is a secure, web-based software platform designed to support data capture for research studies (20,21). The fact that everyone can take part in the study enables us to identify depressive symptoms in patients with various underlying psychiatric conditions.

**Table 1.**
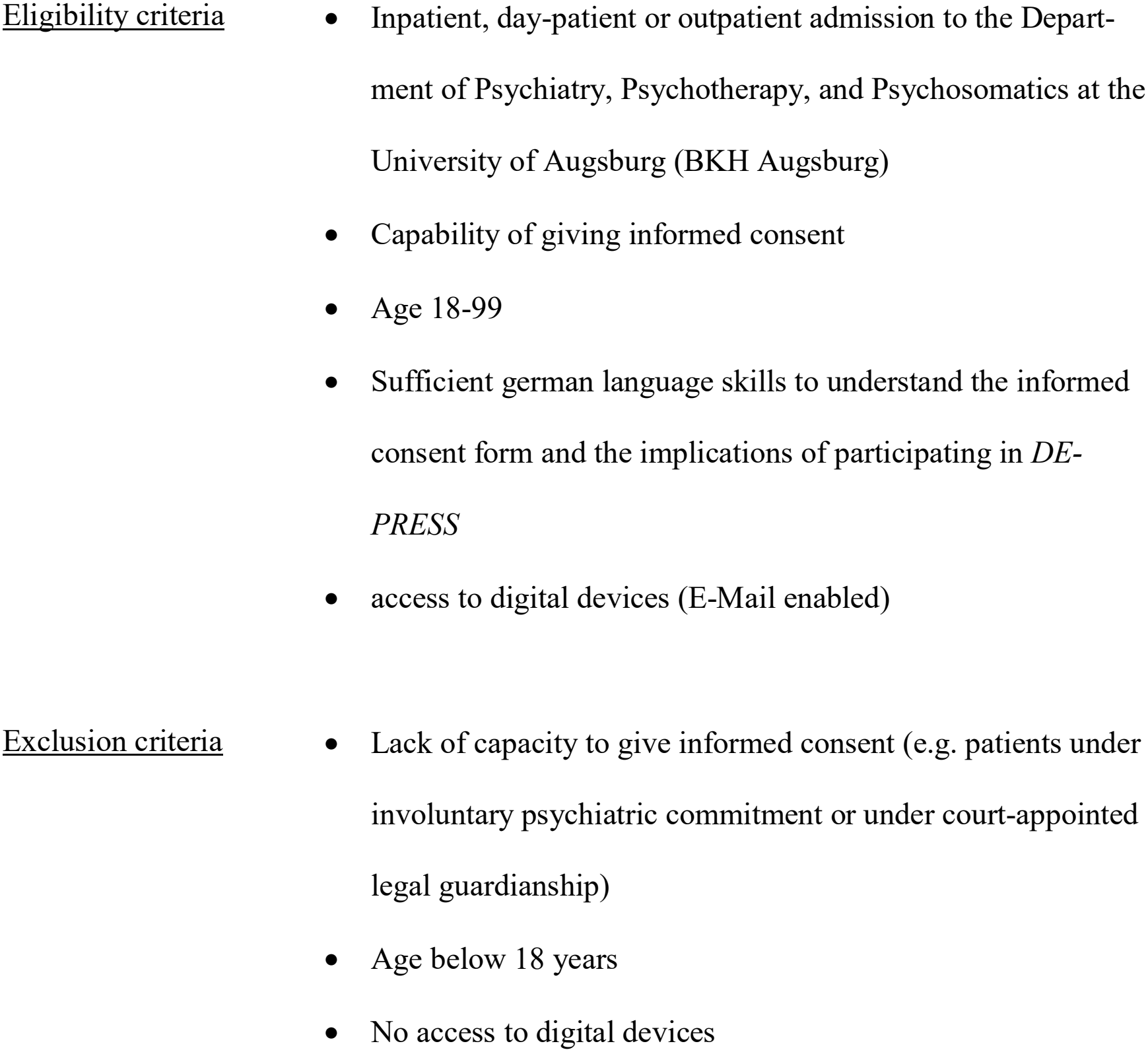
Criteria for selection of DEPRESS participants.

|  |  |
|---|---|
| Eligibility criteria | • Inpatient, day-patient or outpatient admission to the Depart-ment of Psychiatry, Psychotherapy, and Psychosomatics at the University of Augsburg (BKH Augsburg)<br>• Capability of giving informed consent<br>• Age 18-99<br>• Sufficient german language skills to understand the informed consent form and the implications of participating in *DE-PRESS*<br>• access to digital devices (E-Mail enabled) |
| Exclusion criteria | • Lack of capacity to give informed consent (e.g. patients under involuntary psychiatric commitment or under court-appointed legal guardianship)<br>• Age below 18 years<br>• No access to digital devices |

### DEPRESS participant selection process

Participant recruitment is carried out using multiple strategies, led by a dedicated recruitment team to maximize sample size. The first approach involves introducing the study to staff members on relevant wards, distributing flyers (Flyers are available upon request.), and sending regular email reminders to the entire hospital staff to encourage patient participation whenever feasible (e.g., during ward rounds). The second approach includes attending patient Morning Meeting to briefly present the cohort study to patients and distribute flyers. The third approach involves placing advertisements throughout the institution, encouraging patients to proactively contact the study team. Once a patient expresses interest, the recruitment team approaches the patient, provides detailed information and documents containing the informed consent (IC). After the IC is signed, the participant receives a copy of the IC and, via email, links to the questionnaires.

### Individual study timeline

From that point on, the study team remains available to address any questions or concerns, although the links to the online questionnaires are automatically sent via the REDCap platform. Individual participation in the study is limited to a maximum of 12 months. The following table [Table 2 after this paragraph] illustrates the time points and study visits, when the participants receive online questionnaires: The first is sent out on the day of inclusion, followed by additional questionnaires after 14 and 28 days, and then at intervals of three months up to a maximum period of one year [Figure 1 After this paragraph]. Both inpatients and outpatients receive the same questionnaires. If inpatient study participants are discharged, they continue to receive the questionnaires at the previously defined intervals. The following data is also collected at these timepoints: Days of incapacity to work (if applicable) (DI), doctor visits (DV), inpatient admissions (IA), return to the workplace/training place/apprenticeship (WO). By collecting this data, we aim to gain insights into the entire course of treatment, reintegration into everyday life, the stability of patients and their support network. In addition, we collect sociodemographic data (SD) such as housing situation, employment status, income and marital status. We assess the medical history (MH) in relation to various illnesses, including the date of the initial diagnosis and current psychiatric medication. We assess subjective experiences of discrimination (SDE) due to mental health using two self-constructed items. The study team extracts routine data from the medical records on comorbidities, risk factors, medication, diagnostic procedures, clinical characteristics, laboratory results and any complications during the course of treatment.

**Figure 1.**
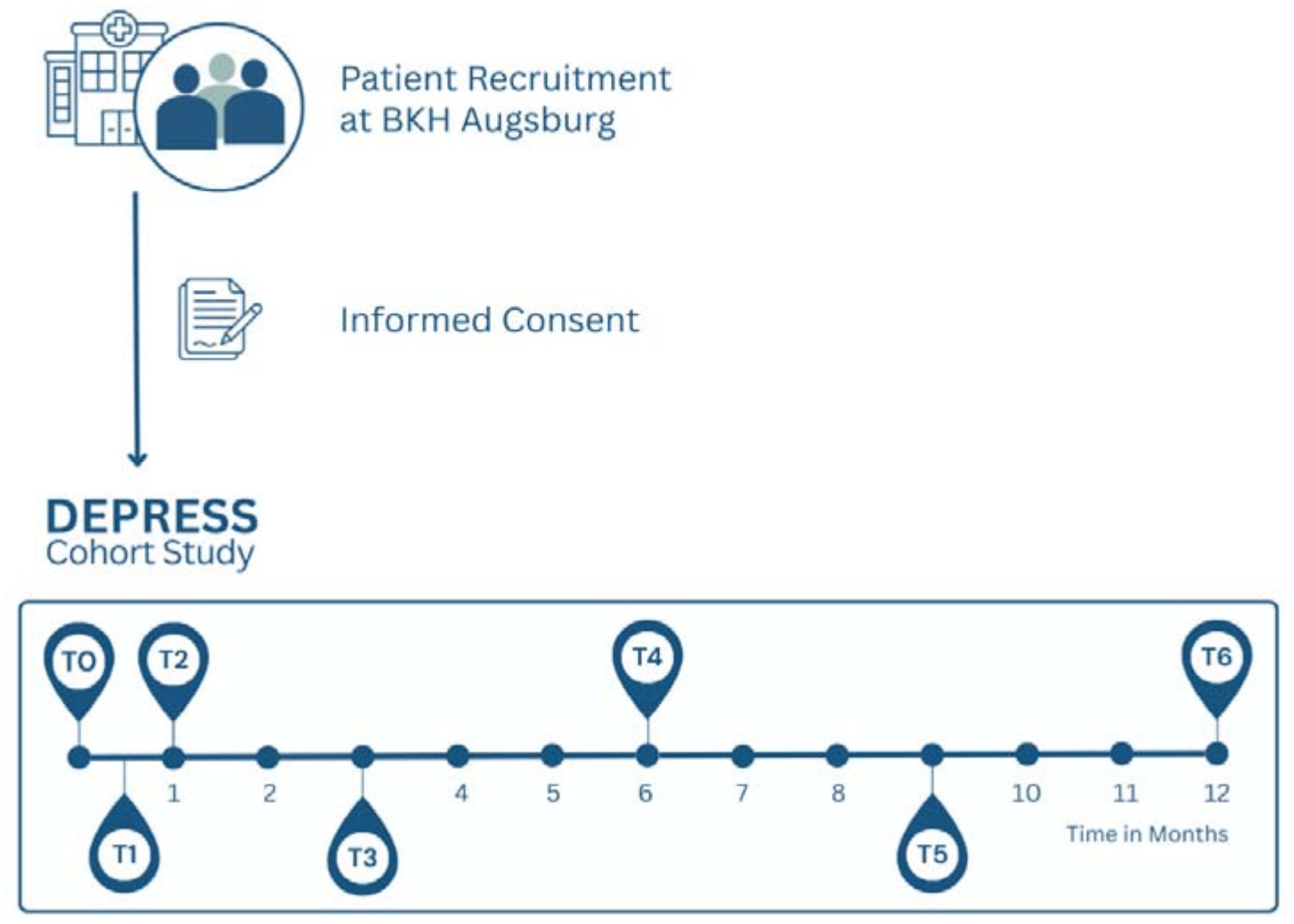
Study Flow-Chart.

**Table 2.** Visit matrix.

| **Visit** | **T<sub>0</sub>** | **T<sub>1</sub>** | **T<sub>2</sub>** | **T<sub>6</sub>** | **T<sub>7-N</sub>** |
|---|---|---|---|---|---|
| Timeline (days) | Baseline | 14 | 28 | 84 | Follow-Up plus 84 |
| PHQ-9 | X | X | X | X | X |
| BDI | X | X | X | X | X |
| WHO-5 | X | X | X | X | X |
| QoL | X | X | X | X | X |
| EQ-5D-5L | X | X | X | X | X |
| PSQ | X | X | X | X | X |
| SSMI | X | X | X | X | X |
| CTQ | X |  |  |  |  |
| SD | X |  |  |  |  |
| KA | X |  |  |  |  |
| ADM | X |  |  | X |  |
| SDE | X |  |  |  |  |
| AU |  |  | X | X | X |
| AB |  |  | X | X | X |
| SDE |  |  | X | X | X |
| WO |  |  | X | X | X |
| MOP | X |  |  |  |  |

*PHQ-9: Questionnaire for the assessment of depression;* (30,31) *BDI: Beck Depression Inventar; WHO-5: World Health Organisation (WHO) index of well-being;* (32,33) *QoL: WHO-QoL Bref: WHO quality of life scale;* (34,35) *EQ-5D: European Quality of Life 5 Dimensions 5 Level Version,* (36) *PSQ: Questionnaire for the assessment of subjective stress;* (37,38) *SSMI: Social Stigma of Mental Illness,* (39) *CTQ: Childhood Trauma Questionnaire,* (40,41) *SD: Sociodemographics; MH: Medical history; ADM: Acceptance of digital medicine;* (42) *SDE: Subjective experience of discrimination; SA: Inpatient admissions; WO: Return to work/training/education. MOP: Mobility panel.* (43)

### DEPRESS outcomes and other assessments

#### Psychiatric Outcomes (Questionnaires)

The questionnaires are administered either as an online questionnaire on a tablet. The online version is programmed using the REDCap software (20). All instruments are administered as self-reporting questions. The supplementary [see Supplementary Material 1] shows a detailed overview of the questionnaires listed above as well as a short description of them.

#### Biomarkers (Bloodsamples)

Participants are invited to participate (optional) at the Munich Mental Health Biobank (project number 18–716) at the Department of Psychiatry and Psychotherapy, University Hospital of the Ludwig-Maximilian University Munich, Germany, where our clinic is a recruiting center in the context of the German Center for Mental Health (DZPG), site Munich-Augsburg.

#### Statistical Analysis

Descriptive and inferential statistical analyses will be conducted to address the study objectives. Depending on data characteristics, appropriate summary statistics will be used to describe categorical and continuous variables. The choice of inferential methods will be guided by the distribution, scale, and structure of the data. Depending on the analytical context, suitable tests such as paired t-tests, repeated-measures ANOVA, non-parametric alternatives, ANCOVA, or regression analyses may be applied to examine within- and between-group differences as well as associations between key variables. Where relevant, post-hoc or sensitivity analyses will be conducted to further explore significant findings and assess the robustness of the results. Statistical analyses will be conducted using suitable statistical software packages, such as JASP, SPSS, Python, or R.

The study aims to recruit a sufficiently large and representative sample of patients receiving psychiatric treatment at the BKH Augsburg, including inpatients, day-care patients, and outpatients. Recruitment and data collection are planned to continue until 2028. Against this backdrop, data collection was temporarily paused in 2026 for interim analysis and methodological review. As of early March 2026, this included N=408 patients. During this pause, the data collected to date are being analyzed, and the questionnaires and study procedures are being evaluated for possible revision. As this is a naturalistic observational study, sample size calculation was precluded for exploratiory analyses. For the above mentioned primary endpoint, the respective sample size calculation was conducted using G*Power (22)for a multiple linear regression model (fixed model, R² deviation from zero). Since the central confirmatory research question concerns the multiple linear regression model used to predict quality of life at 12 months based on depressive symptoms (PHQ-9) as well as additional predictors, this procedure was taken as the power-limiting basis, as it includes the highest number of simultaneously tested predictors. Assuming a small effect (f² = 0,05), a significance level of α = 0,05, a statistical power of 1−β = 0,80 and 15 predictors, the required minimum sample size was N=389.

For exploratory analyses, the target number of participants is further based on feasibility considerations and previous admission data from the clinic. Given the annual number of patients treated for depressive disorders at the study site, the inclusion of at least 400 patients during the planned recruitment period is considered achievable. The final sample size will depend on the number of eligible and consenting patients during this timeframe. Each participant’s study involvement will be limited to a maximum duration of 12 months.

## Discussion

Depressive symptoms represent a complex, multifactorial phenomenon that occurs not only in MDD but is also frequently associated with somatic diseases, where their prevalence can reach up to 41%. Underlying biological mechanisms – including low-grade inflammation, neurotransmitter dysregulation, and medication-related effects - contribute to this bidirectional relationship, underscoring the need for integrated, interdisciplinary approaches. Existing cohort studies in Germany have largely focused on isolated biological or lifestyle factors, neglecting a holistic integration of psychological, somatic, and environmental influences (23). The DEPRESS study addresses this gap through the prospective observation of depressive symptom trajectories over 12 months in a real-world acute psychiatric setting, integrating clinical, biological, lifestyle, and environmental data to identify key determinants of symptom development and course. Complementing the published DESIE protocol (19)—which establishes a somatic cohort for patients with severe diseases like stroke or myocardial infarction recruited at University Hospital Augsburg — DEPRESS extends this research landscape by establishing an independent psychiatric cohort at the adjacent BKH Augsburg, capturing depression trajectories across the full treatment spectrum. Together with the published DESIE protocol, both studies form a complementary research infrastructure enabling cross-diagnostic analyses through harmonized methodologies.

The prospective cohort design enables the generation of a comprehensive real-world dataset through repeated assessments of personal, clinical, lifestyle, and environmental factors across multiple pre-defined time points. Recruitment from one of the largest psychiatric hospitals in the region (BKH Augsburg; over 3.000 patients with depressive disorders annually) ensures a heterogeneous, representative population that reflects real-world clinical conditions and supports high data validity. Standardized digital data collection via REDCap – including validated instruments such as the PHQ-9, WHO-5, and CTQ – reduces assessment variability and enables precise trajectory analyses. Synergistically, methodological harmonization with DESIE’s digital assessments further facilitates cross-cohort comparability. Finally, the study design is readily scalable: should the results prove robust, the protocol could be extended to the eight additional sites within the Bezirkskliniken Schwaben network, substantially broadening the study’s representativeness and generalizability.

Our research thus contributes to the growing body of literature on depressive symptoms, which is recognized as a complex, multifactorial symptom burden influenced by biological, psychological, and environmental factors (16). Psychological factors such as adverse childhood experiences and early life stress have been identified as contributors to depression (24,25), alongside environmental influences like socioeconomic status, family environment, long-term work-related stress, and unemployment, especially if means-tested benefits are received.

A potential limitation of this study is its restricted generalizability due to the exclusive focus on patients treated at BKH Augsburg. Despite the initial monocentric design, the study benefits from high data validity, as it reflects real-world clinical conditions. The heterogeneous patient population allows for a comprehensive investigation of risk factors and disease trajectories, generating findings that closely mirror routine clinical practice and strengthening the study’s contribution to understanding depression.

Although the present study is conducted at a single site, the design and assessment procedures are well suited for implementation in other psychiatric and somatic hospitals. As a further option, the study concept and its assessment battery could be transferred and evaluated at the eight additional sites within the hospital network (Bezirkskliniken Schwaben) or other clinical settings. This scalability would allow external validation of the findings and support broader implementation of structured depression assessment and monitoring in routine care.

### Declarations

#### Ethics approval and consent to participate

##### Ethics and Study Registration

The study was approved by the Ethics Committee of the Medical Faculty at Ludwig-Maximilians-University Munich (Ref. 24-0037) and was registered in the German Clinical Trials Register (DRKS; DRKS00033823) prior to the commencement of participant recruitment, which is recognized as a primary registry within the WHO International Clinical Trials Registry Platform (ICTRP). The study is conducted in full accordance with the ethical principles of the latest revision of the Declaration of Helsinki and in compliance with applicable local legal and regulatory requirements. It does not qualify as a study under the German Medicinal Products Act (AMG) or the German Medical Devices Act (MPG). The safety guidelines outlined below regarding risk management and data protection will be strictly adhered to.

##### Informed Consent

Patients at BKH Augsburg who are interested in the study are informed about the aims, procedure and possible risks of the study in a personal discussion with trained medical staff. The discussion is based on a written document containing all important information on the procedure, data protection, contact options and the consent forms for the patients. Patients are expressly assured that participation in the study is voluntary and that they can refuse to participate or withdraw their consent at any time without any adverse consequences. The documents will be kept at BKH Augsburg until the end of the project and participants receive a copy of this form.

##### Potential disclosure of risk information

Participants in the study are not expected to experience any complications as a result of completing the questionnaires.

##### Consent for publication

Not applicable

#### Availability of data and materials

##### Privacy of personal data

All personal data are treated confidentially and handled in accordance with data protection regulations. Pseudonymized research data are processed at the BKH Augsburg and the Institute for Digital Medicine at the University Hospital Augsburg will be processed and stored. Research data will be stored for up to 10 years after the end of active study participation under standardized security conditions.

##### Authors’ contributions

All authors read and approved the final manuscript

##### Authors’ information

Not applicable

##### Dissemination plan

The results will be communicated to various audiences, including the scientific community, research participants, patients, the general public, industry, regulatory authorities and policy makers. The types of communication will include science-to-science dissemination via peer-reviewed publications in international journals, presentations at national and international scientific conferences, and contributions to academic symposia. Science-to-media activities will encompass press releases, expert interviews with science journalists, and contributions to professional networks and platforms (e.g. LinkedIn). Science-to-public communication will include regular updates on the project website, posts on social media channels (e.g., Instagram, X), and public outreach events aimed at patients, caregivers, and the broader community. All dissemination activities will be coordinated and tracked via the digiBRAVE project website (https://digibrave-bayern.de/), which serves as the central hub for public-facing project information.

## Supporting information

supplemental material 1 questionnaires

supplemental material 2 abbreviations

## Data Availability

Study protocol - so no available data yet.

## Acknowledgements

We thank all members for contributing to this project and especially the Bavarian State Ministry of Health, Care and Prevention for funding the study. The development of this publication was funded by the German Center for Mental Health (MUC 6, FKZ: 01EE2503C to Alkomiet Hasan).

---

**Supplementary Material 1** List of questionnaires used in the study and a brief description of them

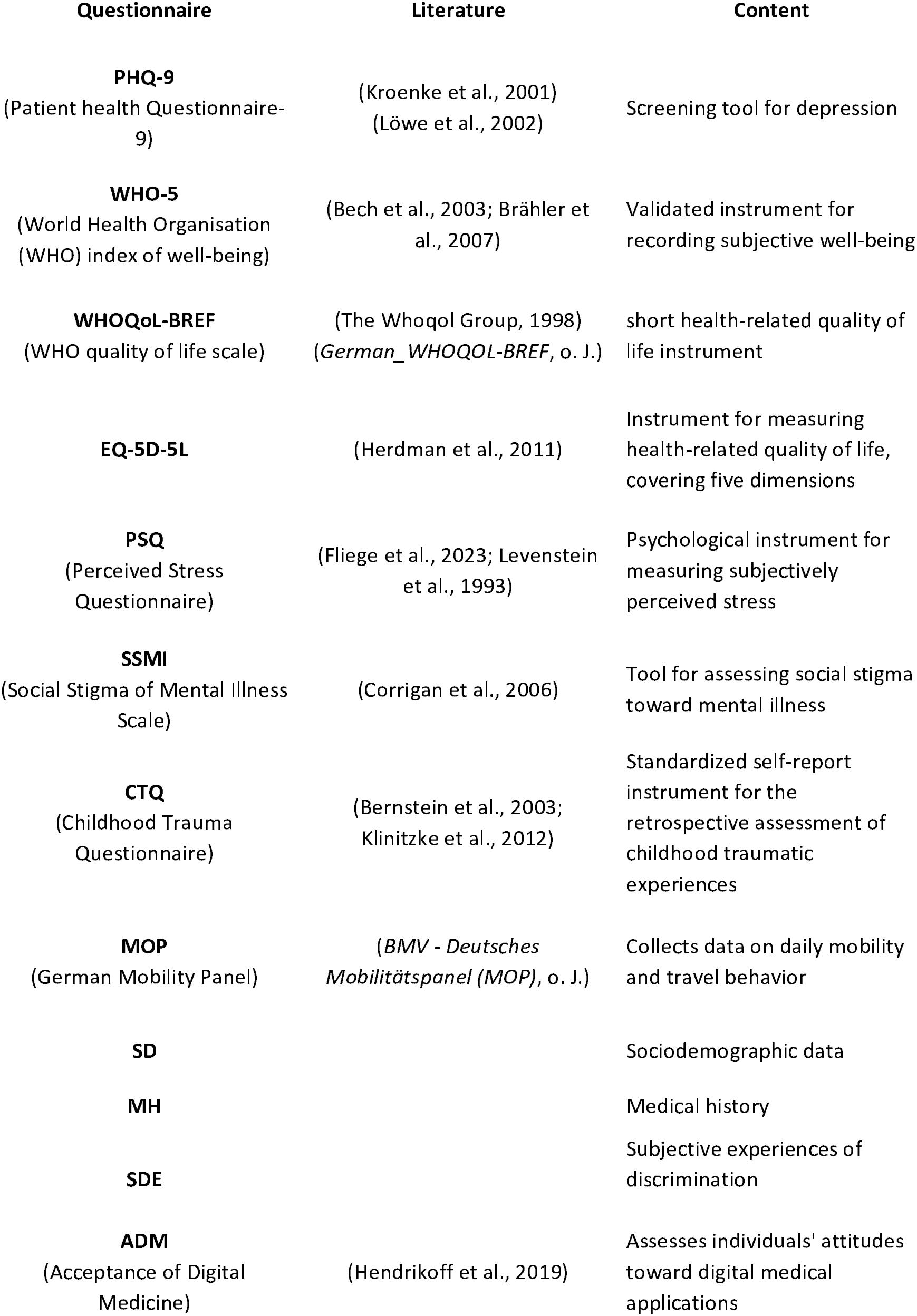

**Supplementary Material 2** List of Abbreviation

## References

1. Friedrich MJ. Depression Is the Leading Cause of Disability Around the World. JAMA. 18. April 2017;317(15):1517. doi:10.1001/jama.2017.3826

2. Berk M, Köhler-Forsberg O, Turner M, Penninx BWJH, Wrobel A, Firth J, u. a. Comorbidity between major depressive disorder and physical diseases: a comprehensive review of epidemiology, mechanisms and management. World Psychiatry. Oktober 2023;22(3):366–87. doi:10.1002/wps.21110

3. Petrova D, Catena A, Rodríguez-Barranco M, Redondo-Sánchez D, Bayo-Lozano E, Garcia-Retamero R, u. a. Physical Comorbidities and Depression in Recent and Long-Term Adult Cancer Survivors: NHANES 2007–2018. Cancers. 5. Juli 2021;13(13):3368. doi:10.3390/cancers13133368

4. Moussavi S, Chatterji S, Verdes E, Tandon A, Patel V, Ustun B. Depression, chronic diseases, and decrements in health: results from the World Health Surveys. The Lancet. September 2007;370(9590):851–8. doi:10.1016/S0140-6736(07)61415-9

5. Steffen A, Nübel J, Jacobi F, Bätzing J, Holstiege J. Mental and somatic comorbidity of depression: a comprehensive cross-sectional analysis of 202 diagnosis groups using German nationwide ambulatory claims data. BMC Psychiatry. Dezember 2020;20(1):142. doi:10.1186/s12888-020-02546-8

6. Otten D, Ernst M, Werner AM, Tibubos AN, Reiner I, Brähler E, u. a. Depressive symptoms predict the incidence of common chronic diseases in women and men in a representative community sample. Psychol Med. Juli 2023;53(9):4172–80. doi:10.1017/S0033291722000861

7. Pozuelo L, Zhang J, Franco K, Tesar G, Penn M, Jiang W. Depression and heart disease: What do we know, and where are we headed? CCJM. Januar 2009;76(1):59–70. doi:10.3949/ccjm.75a.08011

8. Grace AA. Dysregulation of the dopamine system in the pathophysiology of schizophrenia and depression. Nat Rev Neurosci. August 2016;17(8):524–32. doi:10.1038/nrn.2016.57

9. Bornand D, Reinau D, Jick SS, Meier CR. β-Blockers and the Risk of Depression: A Matched Case–Control Study. Drug Saf. Februar 2022;45(2):181–9. doi:10.1007/s40264-021-01140-5

10. Hong JS, Tian J, Wu LH. The Influence of Chemotherapy-Induced Neurotoxicity on Psychological Distress and Sleep Sisturbance in Cancer Patients. Current Oncology. 1. August 2014;21(4):174–80. doi:10.3747/co.21.1984

11. Nasereddin L, Alnajjar O, Bashar H, Abuarab SF, Al-Adwan R, Chellappan DK, u. a. Corticosteroid-Induced Psychiatric Disorders: Mechanisms, Outcomes, and Clinical Implications. Diseases. 23. November 2024;12(12):300. doi:10.3390/diseases12120300

12. Kupfer DJ, Frank E, Phillips ML. Major depressive disorder: new clinical, neurobiological, and treatment perspectives. The Lancet. März 2012;379(9820):1045–55. doi:10.1016/S0140-6736(11)60602-8

13. Liao SC, Ma HM, Lin YL, Huang WL. Functioning and quality of life in patients with somatic symptom disorder: The association with comorbid depression. Comprehensive Psychiatry. April 2019;90:88–94. doi:10.1016/j.comppsych.2019.02.004

14. Pedro Costa A, Da Silva Brito I, Mestre TD, Matos Pires A, José Lopes M. Meshing Anxiety, Depression, Quality of Life, and Functionality in Chronic Disease. Healthcare. 2. März 2025;13(5):539. doi:10.3390/healthcare13050539

15. Carney RM, Freedland KE. Depression in patients with coronary artery disease: a more significant problem than previously recognized? European Heart Journal - Quality of Care and Clinical Outcomes. 1. Oktober 2017;3(4):262–3. doi:10.1093/ehjqcco/qcx019

16. Remes O, Mendes JF, Templeton P. Biological, Psychological, and Social Determinants of Depression: A Review of Recent Literature. Brain Sciences. 10. Dezember 2021;11(12):1633. doi:10.3390/brainsci11121633

17. Cuijpers P, Dekker J, Hollon SD, Andersson G. Adding Psychotherapy to Pharmacotherapy in the Treatment of Depressive Disorders in Adults: A Meta-Analysis. J Clin Psychiatry. 15. September 2009;70(9):1219–29. doi:10.4088/JCP.09r05021

18. Strawbridge R, Young AH, Cleare AJ. Biomarkers for depression: recent insights, current challenges and future prospects. NDT. Mai 2017;Volume 13:1245–62. doi:10.2147/NDT.S114542

19. Fischer S, Freuer D, Braadt L, Ertl M, Schnoy E, Classen JM, u. a. Depression in patients with severe somatic disease – study protocol of the prospective DESIE-study. BMC Psychol. 9. Dezember 2025;13(1):1352. doi:10.1186/s40359-025-03810-w

20. Harris PA, Taylor R, Thielke R, Payne J, Gonzalez N, Conde JG. Research electronic data capture (REDCap)—A metadata-driven methodology and workflow process for providing translational research informatics support. Journal of Biomedical Informatics. April 2009;42(2):377–81. doi:10.1016/j.jbi.2008.08.010

21. Harris PA, Taylor R, Minor BL, Elliott V, Fernandez M, O’Neal L, u. a. The REDCap consortium: Building an international community of software platform partners. Journal of Biomedical Informatics. Juli 2019;95:103208. doi:10.1016/j.jbi.2019.103208

22. Faul F, Erdfelder E, Buchner A, Lang AG. Statistical power analyses using G*Power 3.1: Tests for correlation and regression analyses. Behavior Research Methods. November 2009;41(4):1149–60. doi:10.3758/BRM.41.4.1149

23. Deutsche Gesellschaft für Psychiatrie und Psychotherapie, Psychosomatik und Nervenheilkunde (DGPPN). DGPPN-Dossier: Psychichste Erkrankungen in Deutschland - Schwerpunkt Forschung [Internet]. 2024. Verfügbar unter: https://www.dgppn.de/_Resources/Persistent/d002bd6ba0e3f9a339fcc667962318e84dd54cb2/2024_DGPPN_Dossier_Forschung.pdf

24. Kendler KS, Ohlsson H, Sundquist J, Sundquist K. The Rearing Environment and Risk for Major Depression: A Swedish National High-Risk Home-Reared and Adopted-Away Co-Sibling Control Study. AJP. 1. Mai 2020;177(5):447–53. doi:10.1176/appi.ajp.2019.19090911

25. Warrier V, Kwong ASF, Luo M, Dalvie S, Croft J, Sallis HM, u. a. Gene–environment correlations and causal effects of childhood maltreatment on physical and mental health: a genetically informed approach. The Lancet Psychiatry. Mai 2021;8(5):373–86. doi:10.1016/S2215-0366(20)30569-1

26. Heinz AJ, Meffert BN, Halvorson MA, Blonigen D, Timko C, Cronkite R. Employment characteristics, work environment, and the course of depression over 23 years: Does employment help foster resilience? Depress Anxiety. September 2018;35(9):861–7. doi:10.1002/da.22782

27. Hoebel J, Maske UE, Zeeb H, Lampert T. Social Inequalities and Depressive Symptoms in Adults: The Role of Objective and Subjective Socioeconomic Status. Uddin M, Herausgeber. PLoS ONE. 20. Januar 2017;12(1):e0169764. doi:10.1371/journal.pone.0169764

28. LeMoult J, Humphreys KL, Tracy A, Hoffmeister JA, Ip E, Gotlib IH. Meta-analysis: Exposure to Early Life Stress and Risk for Depression in Childhood and Adolescence. Journal of the American Academy of Child & Adolescent Psychiatry. Juli 2020;59(7):842–55. doi:10.1016/j.jaac.2019.10.011

29. Zuelke AE, Luck T, Schroeter ML, Witte AV, Hinz A, Engel C, u. a. The association between unemployment and depression–Results from the population-based LIFE-adult-study. Journal of Affective Disorders. August 2018;235:399–406. doi:10.1016/j.jad.2018.04.073

30. Kroenke K, Spitzer RL, Williams JBW. The PHQ-9: Validity of a brief depression severity measure. J Gen Intern Med. September 2001;16(9):606–13. doi:10.1046/j.1525-1497.2001.016009606.x

31. Löwe B, Spitzer RL, Zipfel S. Gesundheitsfragebogen für Patienten (PHQ-D). Komplettversion und Kurzform. Pfizer GmbH; 2002.

32. Bech P, Olsen LR, Kjoller M, Rasmussen NK. Measuring well-being rather than the absence of distress symptoms: a comparison of the SF-36 Mental Health subscale and the WHO-Five well-being scale. Int J Methods Psych Res. Juni 2003;12(2):85–91. doi:10.1002/mpr.145

33. Brähler E, Mühlan H, Albani C, Schmidt S. Teststatistische Prüfung und Normierung der deutschen Versionen des EUROHIS-QOL Lebensqualität-Index und des WHO-5 Wohlbefindens-Index. Diagnostica. April 2007;53(2):83–96. doi:10.1026/0012-1924.53.2.83

34. The Whoqol Group. Development of the World Health Organization WHOQOL-BREF Quality of Life Assessment. Psychol Med. Mai 1998;28(3):551–8. doi:10.1017/S0033291798006667

35. German_WHOQOL-BREF [Internet]. [zitiert 28. Oktober 2025]. Verfügbar unter: https://www.who.int/tools/whoqol/whoqol-bref/docs/default-source/publishing-policies/whoqol-bref/german-whoqol-bref

36. Herdman M, Gudex C, Lloyd A, Janssen Mf, Kind P, Parkin D, u. a. Development and preliminary testing of the new five-level version of EQ-5D (EQ-5D-5L). Qual Life Res. Dezember 2011;20(10):1727–36. doi:10.1007/s11136-011-9903-x

37. Fliege H, Rose M, Arck P, Levenstein S, Klapp BF. PSQ - Perceived Stress Questionnaire [Internet]. ZPID (Leibniz Institute for Psychology) – Open Test Archive; 2023 [zitiert 28. Oktober 2025]. Verfügbar unter: https://www.psycharchives.org/jspui/handle/20.500.12034/364.4 doi:10.23668/PSYCHARCHIVES.12937

38. Levenstein S, Prantera C, Varvo V, Scribano ML, Berto E, Luzi C, u. a. Development of the perceived stress questionnaire: A new tool for psychosomatic research. Journal of Psychosomatic Research. Januar 1993;37(1):19–32. doi:10.1016/0022-3999(93)90120-5

39. Corrigan PW, Watson AC, Barr L. The Self–Stigma of Mental Illness: Implications for Self– Esteem and Self–Efficacy. Journal of Social and Clinical Psychology. Oktober 2006;25(8):875–84. doi:10.1521/jscp.2006.25.8.875

40. Bernstein DP, Stein JA, Newcomb MD, Walker E, Pogge D, Ahluvalia T, u. a. Development and validation of a brief screening version of the Childhood Trauma Questionnaire. Child Abuse & Neglect. Februar 2003;27(2):169–90. doi:10.1016/S0145-2134(02)00541-0

41. Klinitzke G, Romppel M, Häuser W, Brähler E, Glaesmer H. Die deutsche Version des Childhood Trauma Questionnaire (CTQ) – psychometrische Eigenschaften in einer bevölkerungsrepräsentativen Stichprobe. Psychother Psych Med. Februar 2012;62(02):47–51. doi:10.1055/s-0031-1295495

42. Hendrikoff L, Kambeitz-Ilankovic L, Pryss R, Senner F, Falkai P, Pogarell O, u. a. Prospective acceptance of distinct mobile mental health features in psychiatric patients and mental health professionals. Journal of Psychiatric Research. Februar 2019;109:126–32. doi:10.1016/j.jpsychires.2018.11.025

43. BMV - Deutsches Mobilitätspanel (MOP) [Internet]. [zitiert 28. Oktober 2025]. Verfügbar unter: https://www.bmv.de/SharedDocs/DE/Artikel/G/deutsches-mobilitaetspanel.html

