## supplemental material 1 questionnaires for "Influencing Factors, Predictability, Prevention, and Treatment of Depressive Symptoms (DEPRESS): Study Protocol"

| **Questionnaire** | **Literature** | **Content** |
| --- | --- | --- |
| **PHQ-9**  (Patient health Questionnaire-9) | (Kroenke et al., 2001)  (Löwe et al., 2002) | Screening tool for depression |
| **WHO-5**  (World Health Organisation (WHO) index of well-being) | (Bech et al., 2003; Brähler et al., 2007) | Validated instrument for recording subjective well-being |
| **WHOQoL-BREF**  (WHO quality of life scale) | (The Whoqol Group, 1998)  (*German_WHOQOL-BREF*, o. J.) | short health-related quality of life instrument |
| **EQ-5D-5L** | (Herdman et al., 2011) | Instrument for measuring health-related quality of life, covering five dimensions |
| **PSQ**  (Perceived Stress Questionnaire) | (Fliege et al., 2023; Levenstein et al., 1993) | Psychological instrument for measuring subjectively perceived stress |
| **SSMI**  (Social Stigma of Mental Illness Scale) | (Corrigan et al., 2006) | Tool for assessing social stigma toward mental illness |
| **CTQ**  (Childhood Trauma Questionnaire) | (Bernstein et al., 2003; Klinitzke et al., 2012) | Standardized self-report instrument for the retrospective assessment of childhood traumatic experiences |
| **MOP**  (German Mobility Panel) | (*BMV - Deutsches Mobilitätspanel (MOP)*, o. J.) | Collects data on daily mobility and travel behavior |
| **SD** |  | Sociodemographic data |
| **MH** |  | Medical history |
| **SDE** |  | Subjective experiences of discrimination |
| **ADM**  (Acceptance of Digital Medicine) | (Hendrikoff et al., 2019) | Assesses individuals' attitudes toward digital medical applications |
