## supplemental material 2 abbreviations for "Influencing Factors, Predictability, Prevention, and Treatment of Depressive Symptoms (DEPRESS): Study Protocol"

**List of abbreviations**

ADM	acceptance of digital medicine

AMG	Medicinal Products Act

BKH	Bezirkskrankenhaus

CTQ	Childhood Trauma Questionnaire

DI	Days of incapacity to work

digiBRAVE	(digitales Bayerisches (Früh-) Diagnostik-, Präventions- und Therapieprogramm Depression)

DESIE	Depression in Somatic Illness Evaluation

DRKS	German Clinical Trials Register

DV	Doctor visits

DZPG	German Center for Mental Health

EQ-5D	EuroQol five dimensions

IA	Inpatient admissions

IC	Informed Consent

ICD-10	International Statistical Classification of Diseases and Related Health Problems

ICTRP	International Clinical Trials Registry Platform

MDD	Major depressive disorder

MH	Medical History

MOP	Mobility panel

MPG	German Medical Devices Act

PHQ	Patient Health Questionnaire

PSQ	Perceived Stress Questionnaire

QoL	Quality of life

REDCap	Research Electronic Data Capture

SD	Sociodemographic data

SDE	Subjective experience of discrimination

SSMI	Self-Stigma of Mental Illness

WHO	World Health Organization

WO	Workplace
